# Sex- and age-specific delays in uptake of dolutegravir-based antiretroviral therapy after national guidelines recommended its use for adults in six Southern African countries

**DOI:** 10.64898/2026.12.14.26370442

**Authors:** Nanina Anderegg, Elizabeth Zaniewski, Guy Muula, Geoffrey Fatti, Dickman Gareta, Jonathan Euvrard, Ethel Rambiki, Irene Ayakaka, Idiovino Rafael, Cordelia Kunzekwenyika, Matthew P Fox, Matthew Romo, Renee de Waal, Radoslaw Panczak, Cam Ha Dao Ostinelli, Nicola Maxwell, Chido Chinogurei, Confidence Mothiba, Matthias Egger, Gilles Wandeler, Cleophas Chimbetete, Mary-Ann Davies, Eliane Rohner

## Abstract

**Introduction.:** Early safety concerns about dolutegravir (DTG) use at conception led to precautionary WHO guidance regarding DTG use among women of childbearing potential. We described age-sex differences in DTG uptake during rollout in Southern Africa and how these differences evolved over time.

**Methods.:** We analysed routinely collected data from HIV treatment programmes in Lesotho, Malawi, Mozambique, South Africa, Zambia, and Zimbabwe between 2018 and 2025. We defined two cohorts: treatment-naïve individuals initiating antiretroviral therapy (ART) and treatment-experienced individuals receiving a non-DTG regimen at the time of national DTG adoption. For both cohorts, and stratified by country, we assessed DTG uptake over time by age-sex group (women 20-44 years, women <u>≥</u>45 years, men <u>≥</u>20 years) following national DTG adoption.

**Results.:** We included 455,392 adults, of whom 181,865 were in the treatment-naïve cohort and 273,527 in the treatment-experienced cohort. In most countries DTG uptake was lower among women aged 20-44 years compared with men or older women following national DTG adoption, particularly during the early rollout period. The largest differences were seen in Zambia and Malawi, both of which adopted DTG during the WHO precautionary period. In these countries, women aged 20-44 years reached 50% DTG uptake approximately 6-8 months after men. Differences persisted for up to 2-3 years after the end of the WHO precautionary period but had disappeared in all countries by 2025.

**Conclusion.:** Women aged 20-44 years experienced lower and slower uptake of DTG-based ART during early rollout in several Southern African countries, but these differences disappeared over time. Our findings suggest that precautionary safety guidance may contribute to prolonged inequalities in access to preferred treatment, even after recommendations change.

**Key message:** *What is already known on this topic:* Early safety concerns about dolutegravir exposure around conception led to precautionary WHO guidance for women of childbearing potential. Previous studies reported lower dolutegravir uptake among women of childbearing potential, but long-term evidence from Southern Africa was limited.

*What this study adds:* In four of six Southern African countries (Malawi, South Africa, Zambia and Zimbabwe), women aged 20-44 years experienced substantially delayed uptake of dolutegravir-based antiretroviral therapy compared with men, both when initiating and when switching treatment, whereas differences were small in Lesotho and Mozambique. Delays persisted for up to two to three years after the end of the WHO precautionary period, but differences had disappeared in all countries by 2025.

*How this study might affect research, practice or policy:* Precautionary safety guidance issued under uncertainty may contribute to durable inequities in access to more effective treatment that persist even after guidance is revised, underscoring the need for more responsive mechanisms to implement and de-implement such precautions.

## 1 Introduction

Dolutegravir (DTG) is a well-tolerated integrase strand transfer inhibitor (INSTI). It is associated with rapid viral suppression in treatment-naïve people with HIV (PWH) and has a higher genetic barrier to drug resistance than many other antiretroviral drugs including non-nucleoside reverse transcriptase inhibitors (NNRTIs) [1–5]. Since 2015, DTG has been a common component of antiretroviral therapy (ART) regimens in high-income countries. Following a 2017 price-reduction agreement, DTG has become a more affordable option in low- and middle-income countries (LMICs) through a generic fixed-dose combination of tenofovir disoproxil fumarate, lamivudine and DTG (TLD) [6]. Improving access to TLD in LMICs was crucial. The World Health Organization (WHO) estimated in its 2017 HIV Drug Resistance Report that NNRTI pretreatment drug resistance levels in Southern and Eastern Africa had surpassed the threshold of 10% for recommending a change in first-line ART, while resistance levels in Latin America and the Caribbean were approaching this threshold [7].

DTG held promise for mitigating increasing levels of NNRTI drug resistance. However, its initial rollout was complicated by safety concerns, raised in May 2018, of a possible association between maternal DTG use at the time of conception and neural tube defects in their infants [8]. Because the period of potential risk extends from conception to about eight weeks after, often before a pregnancy is recognised, the concern applied to all women who might become pregnant. In response, WHO’s July 2018 interim guidance issued a note of caution on DTG use in women and adolescent girls of childbearing potential: DTG could be used with consistent and reliable contraception and informed choice [9]. Subsequent studies provided additional evidence on DTG’s safety, suggesting that its benefits outweighed potential risks [10–12]. Therefore, in mid-2019, the WHO expanded its recommendation for first- and second-line DTG-based ART to all adults and adolescents with HIV, regardless of childbearing potential [13]. This included guidance to consider switching virologically suppressed PWH from NNRTI-based to DTG-based ART.

Despite this updated guidance, observational studies in LMICs reported lower early DTG uptake among female adolescents and women of childbearing potential [14–16]. A recent multicountry study, mostly from East and Central Africa, found that these disparities persisted two years after WHO’s 2019 recommendation (three years in the subset with longer follow-up), concentrated in countries whose initial guidelines restricted DTG use among women of reproductive age [16]. However, follow-up ended while disparities were still present, leaving it unclear whether and when equitable uptake was eventually achieved. Evidence from Southern Africa, which carries the highest HIV burden globally [17], has also been limited. We therefore described country-specific DTG rollout through 2025 in six Southern African countries, quantifying both the magnitude and duration of sex- and age-specific differences in DTG uptake at ART initiation and regimen switching.

## 2 Methods

### 2.1 Data sources & Study population

The International epidemiology Databases to Evaluate AIDS (IeDEA) consortium (https://www.iedea.org) collects de-identified routine clinical data from PWH enrolled in participating HIV treatment and care programs across multiple global regions [18,19]. Data collected in IeDEA include demographic information, clinical visits, laboratory results and prescribed ART regimens. In this study, we used data from the IeDEA Southern Africa region, which includes over 1.5 million PWH receiving care at public-sector HIV treatment programs in Lesotho, Malawi, Mozambique, South Africa, Zambia and Zimbabwe [20].

National DTG adoption was defined as the date on which rollout of DTG-based ART for adults began in the national programme, regardless of initial restrictions for specific groups (e.g. women of childbearing potential) or phased rollout. For each country, we identified the national DTG adoption date from policy documents, literature and personal correspondence. If the exact date of DTG adoption was unknown, we used the first day of the adoption month [21–26].

We included all public-access HIV treatment and care programs participating in IeDEA Southern Africa that prescribed DTG-based ART; two private programs were excluded. Within these programs, we included facilities that contributed data for at least three years after national DTG adoption and at least 100 individuals per cohort. We included individuals aged ≥20 years at national DTG adoption or at ART initiation, whichever was later, who started ART in 2004 or later (i.e. from the start of public-sector ART scale-up in the region), had not received DTG before the national DTG adoption date, and had at least one clinical encounter (visit, ART prescription, or CD4 or viral load measurement) on or after the national DTG adoption date. Individuals starting ART after national DTG adoption had to be ART-naïve and to have started ART before 1 January 2025; individuals who started ART before national DTG adoption date had to have at least one recorded clinic visit. We excluded individuals with missing, incomplete or implausible information on sex, birth date, enrolment, ART regimen or ART initiation date or follow-up.

### 2.2 Cohort definitions and Outcomes

Within each country, we defined two analytic cohorts among eligible individuals:

1. a **treatment-naïve cohort** of individuals who initiated ART on or after the national DTG adoption date. ART initiation was defined as the first receipt of ART, excluding antiretrovirals prescribed for prevention of vertical transmission or other prophylaxis.
2. a **treatment-experienced cohort** of individuals who were receiving a non-DTG-based ART regimen at the time of national DTG adoption.

The outcome of interest was uptake of DTG-based ART. In the treatment-naïve cohort, DTG uptake was a binary outcome assessed at ART initiation (initiation on a DTG-based regimen or not), with time defined as months from national DTG adoption to ART initiation. In the treatment-experienced cohort, DTG uptake was defined as the first recorded switch to a DTG-based regimen. Follow-up began on the national DTG adoption date and ended the day of switching to a DTG-based regimen or, if no switch occurred, at the earliest of database closure, death, transfer out of care, or loss to follow-up.

### 2.3 Age-sex groups

Given the WHO’s 2018 precautionary guidance on DTG use among women of childbearing potential, individuals were categorized into the following age-sex groups at cohort entry: women aged 20-44 years, women aged <u>≥</u>45 years, and men aged <u>≥</u>20 years. Age was defined at ART initiation (treatment-naïve cohort) or national DTG adoption date (treatment-experienced cohort). Although WHO defines reproductive age as 15-49 years, we used an upper limit of 44 years for two reasons. First, few births occur after the age of 44 (in South Africa, for example, births to mothers aged 45-49 years accounted for less than 0.3% of registered births in 2022 [27]). Second, this ensured sufficient numbers of older women for comparison.

### 2.4 Statistical methods

We assessed uptake of DTG-based ART over time since national DTG adoption by age-sex group separately for the treatment-naïve and treatment-experienced cohorts and for each country. Because of the different data structures, uptake has a different meaning in the two cohorts. In the treatment-naïve cohort, uptake is cross-sectional (the proportion of individuals initiating ART at a given time who started a DTG-based regimen) and can increase or decrease over time; in the treatment-experienced cohort, uptake is cumulative (the proportion who had switched to DTG by a given time) and can only increase. This is why uptake is not directly comparable between the two cohorts, and why different methods were needed to model it.

In the treatment-naïve cohort, we modelled the probability of initiating ART on a DTG-based regimen among individuals initiating ART as a function of time since national DTG adoption using generalized additive models (GAMs) with a binomial likelihood and logit link. To flexibly capture non-linear uptake patterns, time since national DTG adoption was modelled using a smooth function with basis dimension k = 4. Age-sex group was included as a categorical covariate, and a separate smooth function of time was fitted for each age-sex group (smooth-by-group interactions), allowing uptake trajectories to vary across age-sex groups.

In the treatment-experienced cohort, we modelled time to switching from a non-DTG-based ART regimen to a DTG-based regimen using Kaplan-Meier methods and flexible parametric survival models, in which administrative end of follow-up, transfer out of care, loss to follow-up and death were treated as censoring. We chose this cause-specific approach rather than a subdistribution hazard approach because we aimed to compare the rate of switching among individuals in care, without the comparison being affected by differences in retention or mortality between age-sex groups. Time since national DTG adoption was modelled using restricted cubic splines with three degrees of freedom to flexibly estimate the baseline hazard of switching. Time-varying effects of age-sex group were included as interactions between age-sex group and a restricted cubic spline of time with two degrees of freedom.

From the fitted models, we estimated the probability of initiating ART on a DTG-based regimen (treatment-naïve cohort) and the cumulative probability of switching to a DTG-based regimen (treatment-experienced cohort) over time by age-sex group. To assess differences in access to DTG-based ART between age-sex groups, we estimated the time required to reach predefined uptake thresholds (50%, 75% and 90%). Relative delays among women aged 20-44 years were defined as the additional time they required to reach each threshold compared with men aged ≥20 years and, separately, with women aged ≥45 years.

We further evaluated differences in DTG uptake between age-sex groups on the relative scale. For the treatment-naïve cohort, we derived time-varying risk ratios (RRs) comparing the probability of initiating DTG across age-sex groups over time. For the treatment-experienced cohort, we derived time-varying cumulative risk ratios (CRRs) comparing the cumulative risk of switching to DTG across age-sex groups. These relative measures (RR, CRR) were evaluated at pre-specified time points defined relative to (i) the country-specific DTG adoption date (3 months, 6 months, 1, 2, and 3 years) and (ii) the end of the WHO precautionary period (0, 0.5, 1, 2, and 3 years). Confidence intervals (CI) for delays, RRs, and CRRs, were obtained using bootstrap resampling (1000 simulations, with parametric bootstrap for the treatment-naïve cohort and non-parametric bootstrap for the treatment-experienced cohort).

All analyses were conducted separately for each country. The R-code is available at https://github.com/naninatamar/DTG_uptake_Southern_Africa.

### 2.5 Ethics

Local review boards and ethics committees approved the use of IeDEA data for research within the IeDEA collaboration. The Ethics Committee of the Canton of Bern (150/14, PB 2016-00273), Switzerland, approved data merging and collaborative analyses. Informed consent for the use of IeDEA routinely collected data has been obtained or waived according to local requirements.

### 2.6 Patient and Public Involvement

Patients and the public were not involved in the study design, conduct, reporting, or dissemination of this research because the study used de-identified routinely collected data and involved no direct patient contact.

## 3 Results

### 3.1 Study population

Of 1,458,873 individuals in IeDEA-SA programmes in the six countries, 1,220,336 received care in public-sector programmes. Of these, 492,746 were eligible, and after excluding 37,354 individuals with missing or inconsistent data, 455,392 adults from nine programs and 419 facilities were included in the analysis (Supplementary Figure 1). Among these, 181,865 individuals (60.9% female) were included in the treatment-naïve cohort and 273,527 adults (67.8% female) in the treatment-experienced cohort (Table 1). Most individuals were followed at health centers (354,517; 77.8%), 72,417 (15.9%) at district hospitals and 20,922 (4.6%) at regional, provincial or university hospitals. Overall, 131,159 (28.8%) individuals were followed at rural or mostly rural facilities, ranging from none in Malawi, where all individuals were followed at urban district hospitals, to all individuals in Mozambique and Zimbabwe. National adoption of DTG-based ART occurred between July 2018 (Zambia) and October 2019 (South Africa). In the treatment-experienced cohort, median time on ART at the national DTG adoption date ranged from 2.6 years in Zambia to 5.5 years in Malawi and Zimbabwe.

**Table 1.** Characteristics of the study setting and of individuals in the treatment-naïve and treatment-experienced cohorts, by country. Countries are ordered by national DTG adoption date. Facility location and level of care refer to the facility of each individual’s last recorded visit (percentages are among all individuals in both cohorts and may not add up to 100% because the facility was unknown for some individuals).

|  | **Zambia** | **Lesotho** | **Malawi** | **Mozambique** | **Zimbabwe** | **South Africa** |
|---|---|---|---|---|---|---|
| **Setting** |  |  |  |  |  |  |
| National DTG adoption date | 1 Jul 2018 | 1 Nov 2018 | 1 Jan 2019 | 1 May 2019 | 1 May 2019 | 1 Oct 2019 |
| Programme(s) | CIDRZ | SolidarMed Lesotho | Lighthouse | SolidarMed Mozambique | SolidarMed Zimbabwe | 4 programmes* |
| Facilities, n | 340 | 8 | 2 | 14 | 34 | 21 |
| Individuals, n | 178,675 | 8,508 | 51,904 | 26,569 | 20,665 | 169,071 |
| **Facility location, n (%)** |  |  |  |  |  |  |
| Urban or mostly urban | 160,819 (90.0) | 857 (10.1) | 51,903 (100.0) | 0 (0.0) | 0 (0.0) | 102,529 (60.6) |
| Rural or mostly rural | 12,425 (7.0) | 7,651 (89.9) | 0 (0.0) | 26,569 (100.0) | 20,665 (100.0) | 63,849 (37.8) |
| **Level of care, n (%)** |  |  |  |  |  |  |
| Health centre | 156,492 (87.6) | 5,229 (61.5) | 0 (0.0) | 15,041 (56.6) | 17,529 (84.8) | 160,226 (94.8) |
| District hospital | 2,571 (1.4) | 3,279 (38.5) | 51,903 (100.0) | 11,528 (43.4) | 3,136 (15.2) | 0 (0.0) |
| Regional, provincial or university hospital | 14,770 (8.3) | 0 (0.0) | 0 (0.0) | 0 (0.0) | 0 (0.0) | 6,152 (3.6) |
| **Treatment-naïve cohort, n (%)** |  |  |  |  |  |  |
| Total | 99,335 | 2,165 | 17,606 | 15,255 | 4,327 | 43,177 |
| Women 20-44 years | 52,738 (53.1) | 1,049 (48.5) | 8,971 (51.0) | 7,449 (48.8) | 2,216 (51.2) | 25,175 (58.3) |
| Women ≥45 years | 6,261 (6.3) | 261 (12.1) | 1,231 (7.0) | 1,721 (11.3) | 445 (10.3) | 3,191 (7.4) |
| Men ≥20 years | 40,336 (40.6) | 855 (39.5) | 7,404 (42.1) | 6,085 (39.9) | 1,666 (38.5) | 14,811 (34.3) |
| **Treatment-experienced cohort, n (%)** |  |  |  |  |  |  |
| Total | 79,340 | 6,343 | 34,298 | 11,314 | 16,338 | 125,894 |
| Women 20-44 years | 41,191 (51.9) | 2,632 (41.5) | 16,151 (47.1) | 6,284 (55.5) | 6,686 (40.9) | 68,461 (54.4) |
| Women ≥45 years | 9,775 (12.3) | 1,591 (25.1) | 5,035 (14.7) | 1,506 (13.3) | 4,458 (27.3) | 21,700 (17.2) |
| Men ≥20 years | 28,374 (35.8) | 2,120 (33.4) | 13,112 (38.2) | 3,524 (31.1) | 5,194 (31.8) | 35,733 (28.4) |
| Time on ART before national DTG adoption, years, median (IQR) | 2.6 (0.9-5.0) | 4.2 (2.1-7.9) | 5.5 (2.6-8.8) | 2.6 (1.1-4.7) | 5.5 (3.0-7.9) | 4.6 (2.3-7.7) |

\*Hlabisa, Khayelitsha, Khethimpilo and Themba Lethu.
ART, antiretroviral therapy; CIDRZ, Centre for Infectious Disease Research in Zambia; DTG, dolutegravir; IQR, interquartile range.

### 3.2 Absolute uptake of dolutegravir over time

In the treatment-naïve cohort, the predicted probability of initiating ART on a DTG-based regimen increased steadily over time following national DTG adoption in all countries (Figure 1A). Uptake reached near-universal levels most rapidly in Lesotho, Malawi, Mozambique and Zimbabwe, where predicted probability of DTG initiation exceeded 99% across all age-sex groups within approximately two years of national adoption. Uptake increased more gradually in Zambia and South Africa, where near-universal (>99%) DTG initiation was reached only after roughly three-and-a-half to four years. By the end of follow-up, 5 to 6.5 years after national DTG adoption depending on the country, the estimated probability of DTG initiation reached approximately 100% in all countries and age-sex groups.

**Figure 1.**
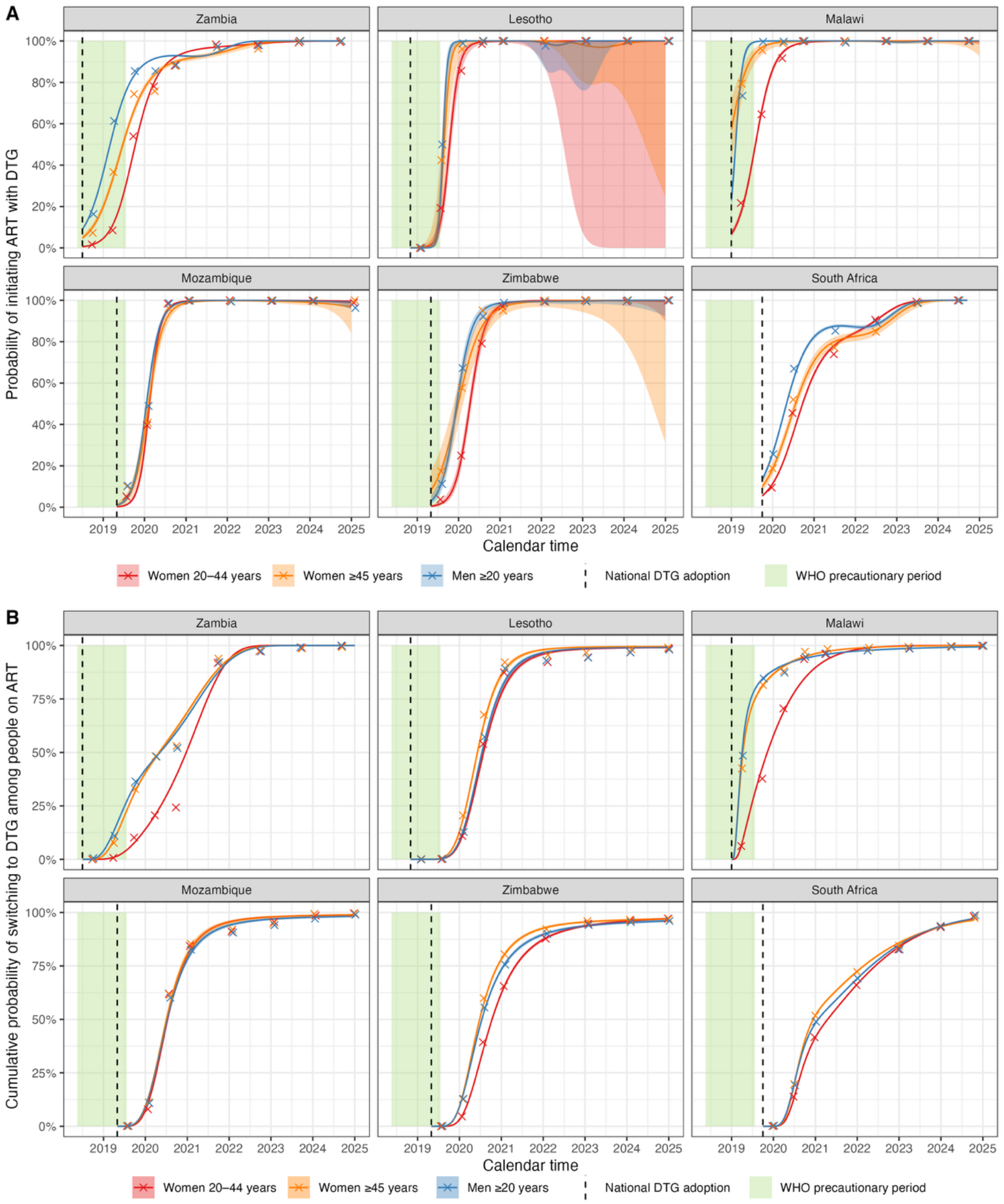
Estimated uptake of dolutegravir-based ART over time. Panel A: Estimated probability of initiating ART with a DTG-based regimen among all people newly initiating ART. Shaded areas are 95% confidence bands; they widen where uptake nears 100% and almost all initiations are DTG-based, reflecting model limitations at the ceiling rather than genuine uncertainty. Crosses indicate crude 6-monthly proportions. **Panel B:** Estimated cumulative probability (with 95% confidence intervals) of switching to DTG among all people on a non-DTG regimen at time of national DTG adoption. Crosses indicate crude estimates from the Kaplan-Meier curve. Death, transfer out and loss to follow-up were treated as censoring, so estimates represent the probability of switching in the absence of these events. The green area corresponds to the WHO precautionary period on DTG use among women of childbearing potential.

Similarly, in the treatment-experienced cohort, the cumulative probability of switching to a DTG-based regimen among individuals receiving non-DTG ART at the time of national DTG adoption rose steadily thereafter, reaching near-universal levels (approximately 97-100%) by the end of follow-up in all countries (Figure 1B). As in the treatment-naïve cohort, switching occurred more rapidly in Lesotho, Malawi, Mozambique, and Zimbabwe, and more gradually in South Africa and Zambia.

### 3.3 Differences between age-sex groups

Differences in DTG uptake between age-sex groups were observed in most countries, particularly during the early roll-out period, with lower predicted probabilities of initiating or switching to DTG among women aged 20-44 years compared with men or older women (Figure 1).

This pattern was most pronounced in Zambia and Malawi, both of which adopted DTG during the WHO precautionary period. In Zambia, for example, one year after national DTG adoption, women aged 20-44 years had an approximately 64% lower probability of initiating ART on a DTG-based regimen than men (RR 0.36, 95% CI 0.35-0.37) and an 86% lower cumulative probability of switching to DTG (CRR 0.14, 95% CI 0.13-0.15) (Figure 2). These differences were reflected in the time required to reach predefined uptake thresholds, which was consistently longer for women aged 20-44 years (Figure 3, Table 2). In the treatment-experienced cohort in Malawi, women aged 20-44 years required 7.2 months (95% CI 7.1-7.4) longer than men to reach 50% uptake, 11.3 months (95% CI 11.1-11.5) longer to reach 75% uptake, and 10.5 months (95% CI 9.7-11.2) longer to reach 90% uptake. In Zambia, the relative delay was similar for 50% uptake (7.6 months; 95% CI 7.1-7.9), but women aged 20-44 years caught up with men thereafter, with a shorter delay for 75% uptake (2.4 months; 95% CI 2.1-2.7) and no remaining difference by 90% uptake (0.1 months; 95% CI -0.3-0.6). In Zimbabwe and South Africa, women aged 20-44 years experienced a substantial delay in DTG uptake relative to men and older women in both cohorts, even though both countries adopted DTG only at the end of, or after, the WHO precautionary period. Delays were smaller elsewhere: in Lesotho a clear delay relative to men was only seen in the treatment-naïve cohort (1.9 months to 50%, 2.8 months to 75%, and 3.8 months to 90% uptake), and in Mozambique delays were minimal in both cohorts.

**Figure 2.**
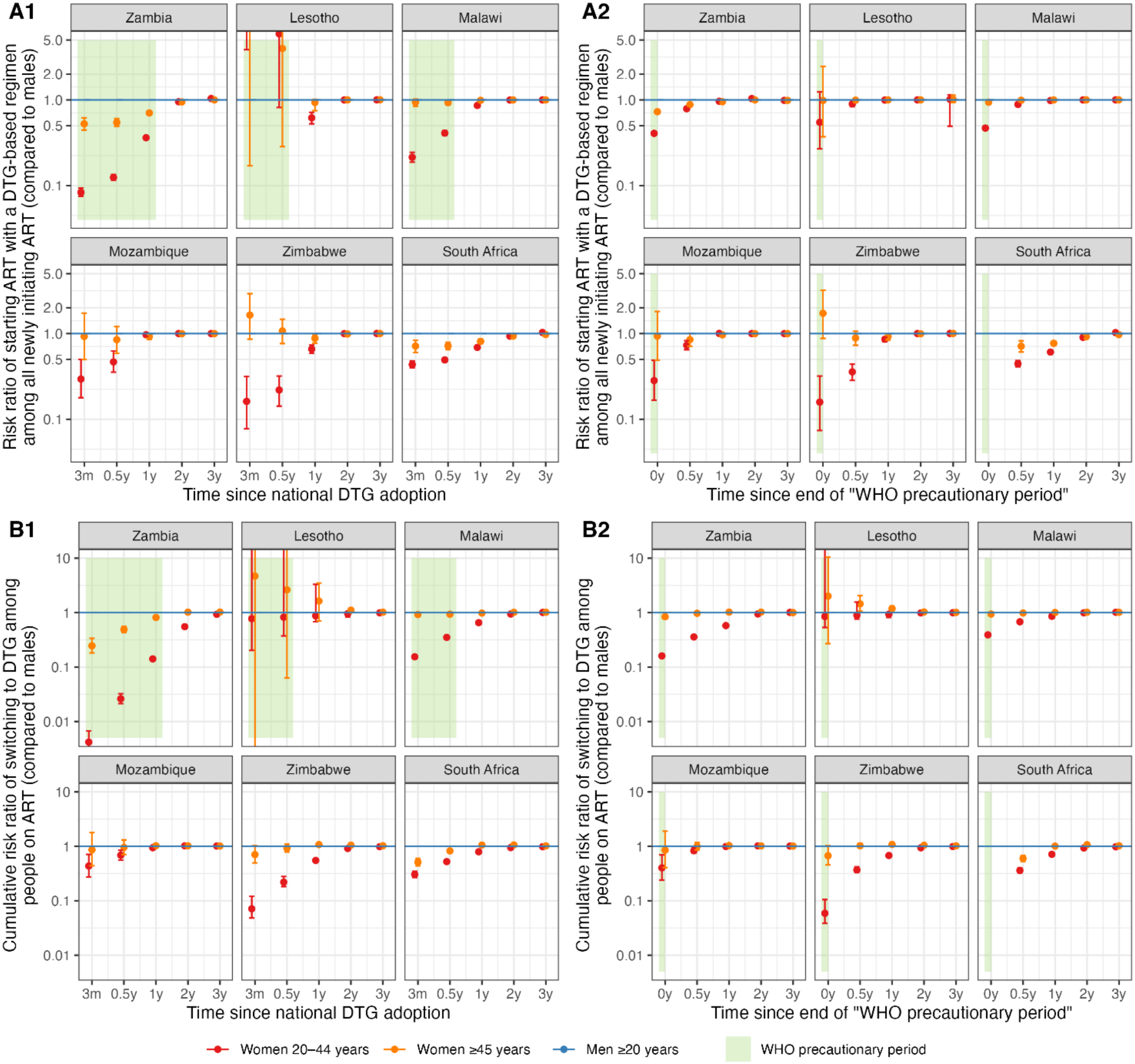
Relative differences in dolutegravir uptake between age-sex groups. Panels (A1-A2) show risk ratios (RRs) for initiating ART on a DTG-based regimen in the treatment-naïve cohort. Panels (B1-B2) show cumulative risk ratios (CRRs) for switching to DTG in the treatment-experienced cohort. Panel A1 and B1 present estimates at specific time points since national DTG adoption, while A2 and B2 present estimates at specific time points following the WHO precautionary guidance period on DTG use among women of childbearing potential. All estimates are relative to men aged ≥20 years. Green areas indicate time points within the WHO precautionary guidance period on DTG use among women of childbearing potential.

**Figure 3.**
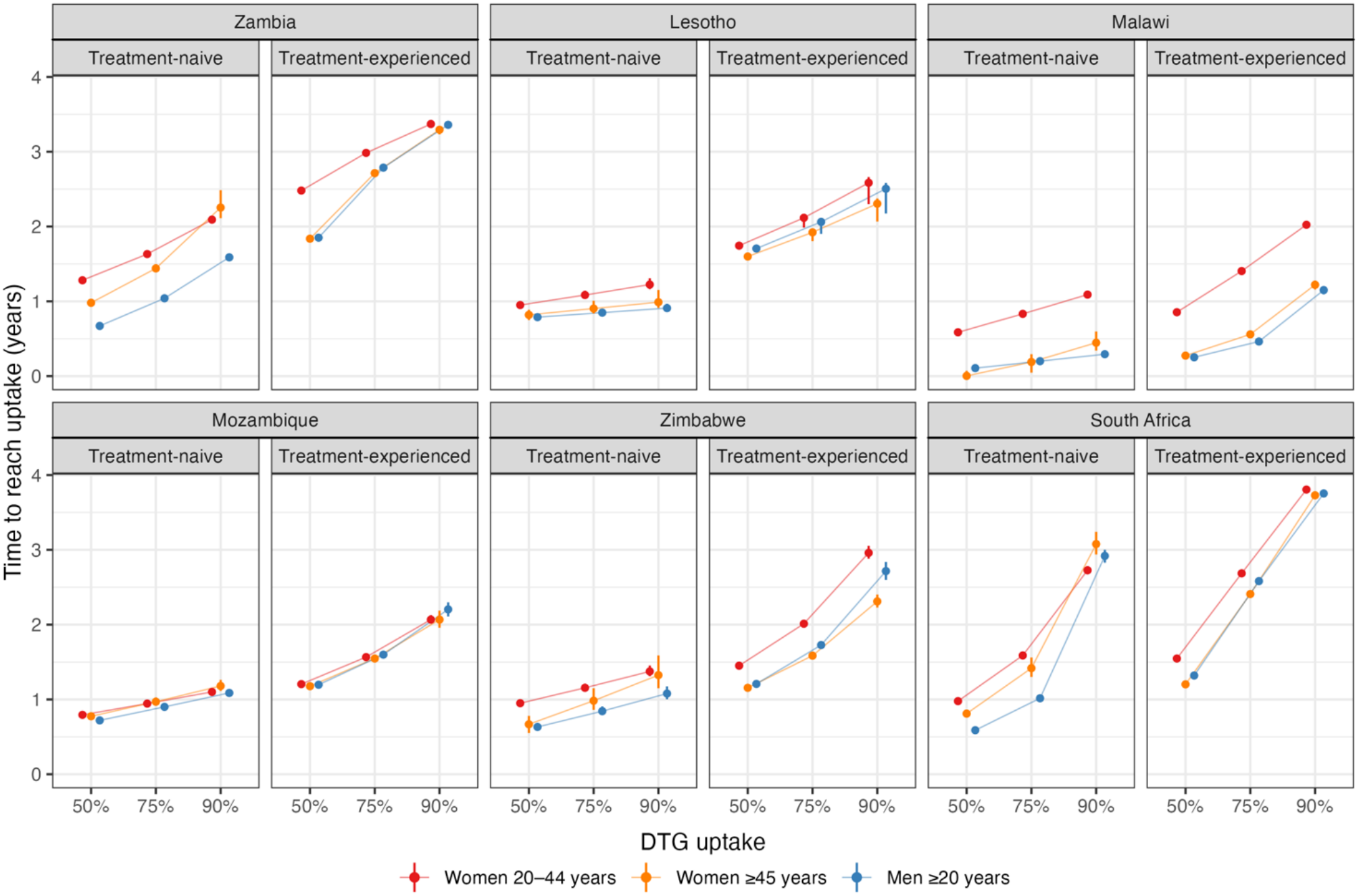
Estimated times to 50%, 75% and 90% DTG uptake. Estimated time (years) to reach 50%, 75% and 90% DTG uptake by age-sex group, cohort (treatment-naïve and treatment experienced) and country. Points are estimates with 95% confidence intervals.

**Table 2.** Estimated relative delays (95% confidence intervals) in reaching 50%, 75% and 90% dolutegravir uptake among women aged 20-44 years compared with men and women aged ≥45 years in the treatment-naïve and treatment-experienced cohorts, by country

|  | **50% uptake** |  | **75% uptake** |  | **90% uptake** |  |
|  | **Delay vs men (months)** | **Delay vs women ≥45 (months)** | **Delay vs men (months)** | **Delay vs women ≥45 (months)** | **Delay vs men (months)** | **Delay vs women ≥45 (months)** |
|---|---|---|---|---|---|---|
| **Treatment-naïve cohort** |  |  |  |  |  |  |
| Zambia | 7.3<br>(7.2-7.5) | 3.6<br>(3.2-4.1) | 7.1<br>(6.9-7.4) | 2.3<br>(1.6-2.9) | 6.0<br>(5.5-6.5) | -1.9<br>(-4.6--0.2) |
| Lesotho | 1.9<br>(1.3-2.6) | 1.6<br>(0.7-2.5) | 2.8<br>(2.1-3.6) | 2.2<br>(0.8-3.1) | 3.8<br>(2.8-5.0) | 2.8<br>(0.5-4.2) |
| Malawi | 5.7<br>(5.4-6.1) | 7.0<br>(6.2-7.2) | 7.6<br>(7.2-8.0) | 7.7<br>(6.5-9.5) | 9.6<br>(9.0-10.1) | 7.7<br>(5.9-9.0) |
| Mozambique | 0.9<br>(0.5-1.2) | 0.2<br>(-0.3-0.9) | 0.5<br>(0.1-0.9) | -0.3<br>(-1.0-0.3) | 0.2<br>(-0.5-0.7) | -1.0<br>(-2.1--0.1) |
| Zimbabwe | 3.8<br>(3.1-4.6) | 3.4<br>(2.0-4.9) | 3.7<br>(2.8-4.6) | 2.1<br>(0.1-3.8) | 3.5<br>(2.1-4.9) | 0.6<br>(-2.6-2.9) |
| South Africa | 4.7<br>(4.3-5.0) | 2.0<br>(1.3-2.7) | 6.9<br>(6.2-7.5) | 2.0<br>(0.3-3.6) | -2.3<br>(-3.4--1.2) | -4.2<br>(-6.1--2.2) |
| **Treatment-experienced cohort** |  |  |  |  |  |  |
| Zambia | 7.6<br>(7.2-7.9) | 7.7<br>(7.3-8.3) | 2.4<br>(2.1-2.7) | 3.3<br>(2.8-3.7) | 0.1<br>(-0.3-0.6) | 0.9<br>(0.2-1.7) |
| Lesotho | 0.5<br>(0.1-1.2) | 1.7<br>(1.3-2.3) | 0.7<br>(-0.1-2.5) | 2.3<br>(1.5-3.7) | 1.0<br>(-0.6-4.1) | 3.4<br>(1.9-5.7) |
| Malawi | 7.2<br>(7.1-7.4) | 7.0<br>(6.8-7.1) | 11.3<br>(11.1-11.5) | 10.2<br>(9.8-10.5) | 10.5<br>(9.7-11.2) | 9.6<br>(8.8-10.4) |
| Mozambique | 0.1<br>(-0.2-0.4) | 0.3<br>(-0.0-0.6) | -0.4<br>(-0.9-0.2) | 0.2<br>(-0.5-0.9) | -1.6<br>(-2.9--0.3) | 0.0<br>(-1.6-1.4) |
| Zimbabwe | 2.9<br>(2.6-3.2) | 3.5<br>(3.3-3.8) | 3.4<br>(2.9-4.0) | 5.1<br>(4.6-5.7) | 2.9<br>(1.3-4.6) | 7.8<br>(6.4-9.3) |
| South Africa | 2.7<br>(2.4-3.0) | 4.1<br>(3.9-4.4) | 1.2<br>(0.9-1.6) | 3.3<br>(2.9-3.8) | 0.6<br>(-0.1-1.1) | 0.9<br>(0.3-1.6) |

When we evaluated DTG uptake relative to the end of the WHO precautionary period, lower DTG uptake in women aged 20-44 years persisted in Zambia, Malawi, Zimbabwe and South Africa and diminished only gradually. Parity with men was generally reached one to two years after the precautionary period ended in the treatment-naïve cohort, and somewhat later, in the treatment-experienced cohort; in South Africa, parity in the treatment-naïve cohort was reached only about three years thereafter (Figure 2). In most countries, this slower uptake was only observed among women aged 20-44 years, whereas DTG uptake among women aged <u>≥</u>45 years was similar to men. However, in Zambia and South Africa, DTG uptake among women aged <u>≥</u>45 years was slightly slower than among men, although still faster than among younger women.

ART programmes in Lesotho and Mozambique showed little evidence of sustained differences between age-sex groups. In Mozambique, women aged 20-44 years had a lower (cumulative) probability of DTG uptake than men in both cohorts during the first three to six months after national adoption but reached parity within the first year – faster than in the countries with persistent delays, particularly in the treatment-experienced cohort (Figure 2). In Lesotho, which adopted DTG approximately eight months prior to the end of the WHO precautionary period, uptake among women aged 20-44 years did not differ clearly from that among men in the months immediately after national adoption; a modest lag emerged around one year after adoption in the treatment-naïve cohort and was resolved within the following year, with no difference at any time point in the treatment-experienced cohort in Lesotho (Figure 1, Figure 2).

## 4 Discussion

In this analysis of over 400,000 adults receiving HIV care in Southern Africa, we found that women of childbearing potential experienced delayed access to DTG-based ART in most countries during the early rollout. The largest differences were observed in Zambia and Malawi, both of which adopted DTG during the WHO precautionary period. In these countries, it took approximately 7 months longer until 50% of women aged 20-44 years were switched to DTG compared with men and older women. Nevertheless, differences decreased over time, and by 2025, DTG uptake was close to 100% across all population subgroups and countries.

Our findings are consistent with previous work and extend it. Romo et al. documented large disparities in DTG uptake among women of reproductive age across 11 LMICs through early 2020, but follow-up ended shortly after the WHO precautionary period, so it remained unclear whether disparities would persist over time [14]. More recently, Brazier et al. showed that disparities were still present at 2 and 3 years after the end of the precautionary period in East and Central African countries where initial DTG guidelines restricted use among women of reproductive age [16]. Our findings add evidence from Southern Africa, the region with the highest HIV burden globally, and extend this observation substantially in time, with more than five years of follow-up after the end of the WHO precautionary period. In our study, disparities were of similar or greater magnitude around the end of the WHO precautionary period. Unlike in Brazier et al., however, they had disappeared in all countries within three years and remained absent until the end of follow-up. Direct comparison is limited by differences not only in setting but also in methods: Brazier et al. treated loss to follow-up, transfer and death as competing events, so their estimates also reflect differences in retention in care, whereas ours more directly reflect differences in the rate of DTG uptake among those in care [14,16].

The timing of the national DTG adoption relative to the WHO precautionary period may partly explain the observed differences in DTG uptake between countries. Zambia and Malawi, both of which adopted DTG during the precautionary period, showed particularly large and prolonged disparities in the DTG uptake between population subgroups. Interestingly, ART programmes in Lesotho, where DTG was also adopted during the precautionary period, showed little to no differences between age-sex groups. Furthermore, differences were also observed in countries where DTG was adopted after the precautionary period ended. This suggests that additional factors operating at the patient, provider, institutional, and health-system level may have influenced how rapidly updated evidence was incorporated into policy and clinical practice [28,29]. One such factor is how DTG was implemented nationally. In South Africa, for example, DTG was adopted after the end of the WHO precautionary period, but women of childbearing potential were initially required to sign a risk acknowledgement form before starting DTG [30]. This additional barrier may have contributed to early disparities, but the requirement was in place for only about four months and can thus not explain why disparities persisted for several years.

Although the delays in DTG uptake were temporary, their public health relevance should not be underestimated. Southern Africa has the highest HIV burden globally and high levels of NNRTI drug resistance [31,32]. Rapid rollout of DTG-based ART was expected to improve treatment outcomes [33]. Even relatively short delays in DTG access translated into many women remaining on less effective regimens for months or years. With more than 30 million people receiving ART globally [34], even small differences in uptake may affect large numbers of people. Although we did not assess clinical outcomes, delayed DTG access may have contributed to slower viral suppression and accumulation of NNRTI resistance at the population level.

More generally, our findings highlight the challenges of acting on early safety signals in the presence of considerable uncertainty. The initial concern about neural tube defects was based on limited data, and the final Tsepamo analysis, including more than 11,000 exposures at conception, found no increased prevalence of neural tube defects [35]. Cautious guidance based on this limited evidence was followed by differential access to a preferred treatment. Even after additional evidence suggested that the benefits of DTG outweighed the potential risks, the effects of this initial precaution were not immediately reversed in most settings. Similarly, during the COVID-19 pandemic, early precautionary policy changes related to the COVID-19 vaccine also persisted after additional evidence became available [36,37]. De-implementation of precautionary restrictions tends to be slow. Moreover, while WHO’s 2018 interim guidance allowed DTG use with consistent contraception and informed choice [9], some national guidelines were initially more restrictive [14,38]. When evidence is limited or uncertain, framing international and national guidance in terms of shared decision-making rather than absolute restrictions (e.g. no DTG for women under 50) may help limit such disparities, particularly in public-sector programmes where guidelines are closely followed. Overall, more responsive and adaptive implementation and de-implementation mechanisms are needed to prevent avoidable delays and inequities in access to effective treatments.

Strengths of our study include the large sample size across six countries in the region most affected by HIV and follow-up through 2025, allowing us to observe almost complete DTG rollout. By including both ART-naïve and treatment-experienced cohorts we were able to assess DTG uptake across different stages of HIV care. However, several limitations need to be considered. Our study is based on data from facilities participating in IeDEA Southern Africa. Although these facilities provide routine HIV care within national ART programmes, they may not be representative of all facilities in each country, for example with respect to geographic location or level of care. We relied on routinely collected information on ART regimens and regimen changes, which may have been incomplete or sometimes inaccurate. We used a single adoption date per country, although in some countries recommendations for switching treatment-experienced individuals followed later than those for ART initiation, or required a suppressed viral load before switching; this may partly explain the slower uptake in the treatment-experienced cohort. In addition, the treatment-experienced cohort included individuals on protease inhibitor-based second- or third-line regimens, for whom switching to DTG was not necessarily recommended. We used age as a proxy for childbearing potential and had no information on pregnancy status, parity, or contraceptive use, all of which may have influenced prescribing decisions. Finally, we could not assess factors such as the timing of guideline dissemination, provider training, medicine availability and prescribing practices, which may have influenced the speed of DTG uptake and may explain some of the variation between and within countries.

In conclusion, women of childbearing potential (20-44 years) experienced delayed access to DTG-based ART during the early rollout in several Southern African countries. These disparities persisted for up to two to three years after the end of the WHO precautionary period, but longer follow-up showed that they eventually resolved. Our findings suggest that precautionary safety guidance may contribute to unequal access to a more effective treatment, even after recommendations change, and highlight the need for timely and consistent implementation, and de-implementation, of updated evidence in clinical practice.

## Funding

This work was supported by the U.S. National Institutes of Health’s (NIH) National Institute of Allergy and Infectious Diseases, the Eunice Kennedy Shriver National Institute of Child Health and Human Development, the National Cancer Institute, the National Institute of Mental Health, the National Institute on Drug Abuse, the National Heart, Lung, and Blood Institute, the National Institute on Alcohol Abuse and Alcoholism, the National Institute of Diabetes and Digestive and Kidney Diseases, and the Fogarty International Center under Award number U01AI069924 and the Swiss National Science Foundation (grants P5R5PM_225275, PZ00-3_232849). The content of this publication is solely the responsibility of the authors and does not necessarily represent the official views of any of the governments or institutions mentioned above.

## Data availability statement

Data were obtained from the International epidemiology Databases to Evaluate AIDS–Southern Africa (IeDEA-SA) and for inquiries about the data, readers can contact them through the online form available at https://www.iedea-sa.org/contact-us/. Further information is available from the corresponding author upon request. The code used for data cleaning and analysis is available at https://github.com/naninatamar/DTG_uptake_Southern_Africa

## CReDiT author statement

- Nanina Anderegg: Methodology, Software, Formal analysis, Visualization, Writing - original draft, Writing - review & editing
- Elizabeth Zaniewski: Methodology, Software, Formal analysis, Data curation, Writing - review & editing.
- Radoslaw Panczak: Methodology, Software, Formal analysis, Writing - review & editing.
- Matthias Egger: Conceptualization, Writing – review & editing.
- Eliane Rohner: Conceptualization, Supervision, Project administration, Writing - original draft, Writing - review & editing.
- Cam Ha Dao Ostinelli; Nicola Maxwell; Chido Chinogurei; Confidence Mothiba: Data curation, Writing - review & editing.
- Guy Muula, Geoffrey Fatti, Jonathan Euvrard, Ethel Rambiki, Irene Ayakaka, Idiovino Rafael, Cordelia Kunzekwenyika, Matthew Fox, Matthew Romo, Renee de Waal, Gilles Wandeler, Cleophas Chimbetete, Mary-Ann Davies: Writing - review & editing.

## Conflict of interest

The authors declare no conflicts of interest.

## Notes

### Competing Interest Statement

The authors have declared no competing interest.

## References

1. Kanters S, Vitoria M, Doherty M, Socias ME, Ford N, Forrest JI, et al. Comparative efficacy and safety of first-line antiretroviral therapy for the treatment of HIV infection: a systematic review and network meta-analysis. Lancet HIV. 2016;3: e510–e520. doi:10.1016/S2352-3018(16)30091-1

2. Kanters S, Vitoria M, Zoratti M, Doherty M, Penazzato M, Rangaraj A, et al. Comparative efficacy, tolerability and safety of dolutegravir and efavirenz 400mg among antiretroviral therapies for first-line HIV treatment: A systematic literature review and network meta-analysis. EClinicalMedicine. 2020;28: 100573. doi:10.1016/j.eclinm.2020.100573

3. Calmy A, Tovar Sanchez T, Kouanfack C, Mpoudi-Etame M, Leroy S, Perrineau S, et al. Dolutegravir-based and low-dose efavirenz-based regimen for the initial treatment of HIV-1 infection (NAMSAL): week 96 results from a two-group, multicentre, randomised, open label, phase 3 non-inferiority trial in Cameroon. Lancet HIV. 2020;7: e677–e687. doi:10.1016/S2352-3018(20)30238-1

4. Venter WDF, Sokhela S, Simmons B, Moorhouse M, Fairlie L, Mashabane N, et al. Dolutegravir with emtricitabine and tenofovir alafenamide or tenofovir disoproxil fumarate versus efavirenz, emtricitabine, and tenofovir disoproxil fumarate for initial treatment of HIV-1 infection (ADVANCE): week 96 results from a randomised, phase 3, non-inferiority trial. Lancet HIV. 2020;7: e666–e676. doi:10.1016/S2352-3018(20)30241-1

5. Walmsley S, Baumgarten A, Berenguer J, Felizarta F, Florence E, Khuong-Josses M-A, et al. Brief Report: Dolutegravir Plus Abacavir/Lamivudine for the Treatment of HIV-1 Infection in Antiretroviral Therapy-Naive Patients: Week 96 and Week 144 Results From the SINGLE Randomized Clinical Trial. JAIDS Journal of Acquired Immune Deficiency Syndromes. 2015;70: 515–519. doi:10.1097/QAI.0000000000000790

6. UNITAID. New high-quality antiretroviral therapy to be launched in South Africa, Kenya and over 90 low- and middle-income countries at reduced price. 2017.

7. World Health Organization (WHO), CDC, The Global Fund. HIV drug resistance report 2017. 2017.

8. Zash R, Makhema J, Shapiro RL. Neural-Tube Defects with Dolutegravir Treatment from the Time of Conception. New England Journal of Medicine. 2018;379: 979–981. doi:10.1056/NEJMc1807653

9. World Health Organization (WHO). Policy Brief: Updated recommendations on first-line and second-line antiretroviral regimens and post-exposure prophylaxis and recommendations on early infant diagnosis of HIV. HIV Treatment - Interim guidance, July 2018. 2018.

10. Phillips AN, Bansi-Matharu L, Venter F, Havlir D, Pozniak A, Kuritzkes DR, et al. Updated assessment of risks and benefits of dolutegravir versus efavirenz in new antiretroviral treatment initiators in sub-Saharan Africa: modelling to inform treatment guidelines. Lancet HIV. 2020;7: e193–e200. doi:10.1016/S2352-3018(19)30400-X

11. Dugdale CM, Ciaranello AL, Bekker L-G, Stern ME, Myer L, Wood R, et al. Risks and Benefits of Dolutegravir- and Efavirenz-Based Strategies for South African Women With HIV of Child-Bearing Potential. Ann Intern Med. 2019;170: 614–625. doi:10.7326/M18-3358

12. Zash R, Holmes L, Diseko M, Jacobson DL, Brummel S, Mayondi G, et al. Neural-Tube Defects and Antiretroviral Treatment Regimens in Botswana. New England Journal of Medicine. 2019;381: 827–840. doi:10.1056/NEJMoa1905230

13. World Health Organization (WHO). Policy Brief. Update of recommendations on first- and second-line antiretroviral regimens, July 2019. 2019.

14. Romo ML, Patel RC, Edwards JK, Humphrey JM, Musick BS, Bernard C, et al. Disparities in Dolutegravir Uptake Affecting Females of Reproductive Age With HIV in Low- and Middle-Income Countries After Initial Concerns About Teratogenicity. Ann Intern Med. 2022;175: 84–94. doi:10.7326/M21-3037

15. Shah N, Esber A, Sean Cavanaugh J, Agaba P, Dear N, Iroezindu M, et al. Transitioning women to first-line preferred TLD regimen is lagging in Sub-Saharan Africa. Clinical Infectious Diseases. 2022. doi:10.1093/cid/ciac555

16. Brazier E, Romo ML, Ciaranello AL, Odhiambo F, Pujari S, Murenzi G, et al. Lingering sex and age disparities in dolutegravir uptake among adults with HIV: a multicountry observational cohort study. BMJ Glob Health. 2026;11: e020159. doi:10.1136/bmjgh-2025-020159

17. Joint United Nations Programme on HIV/AIDS (UNAIDS). AIDSinfo. [Database]. Geneva: UNAIDS. https://aidsinfo.unaids.org/. 2026.

18. IeDEA. International epidemiologic Databases to Evaluate Aids. [cited 20 May 2026]. Available: https://www.iedea.org/

19. Duda SN, Musick BS, Davies M-A, Sohn AH, Ledergerber B, Wools-Kaloustian K, et al. The IeDEA Data Exchange Standard: a common data model for global HIV cohort collaboration. 2020. doi:10.1101/2020.07.22.20159921

20. Chammartin F, Dao Ostinelli CH, Anastos K, Jaquet A, Brazier E, Brown S, et al. International epidemiology databases to evaluate AIDS (IeDEA) in sub-Saharan Africa, 2012–2019. BMJ Open. 2020;10: e035246. doi:10.1136/bmjopen-2019-035246

21. Ministry of Health Malawi. TLD roll-out in Malawi. 2019.

22. U.S. President’s Emergency Plan for AIDS Relief (PEPFAR). Zimbabwe Country Operational Plan 2019. Strategic Direction Summary. 2019.

23. U.S. President’s Emergency Plan for AIDS Relief (PEPFAR). Mozambique Country Operational Plan 2019. Strategic Direction Summary. 2019.

24. U.S. President’s Emergency Plan for AIDS Relief (PEPFAR). Zambia Country Operational Plan (COP) 2019. Strategic Direction Summary. 2019.

25. U.S. President’s Emergency Plan for AIDS Relief (PEPFAR). Lesotho Country Operational Plan (COP) 2019. Strategic Direction Summary. 2019.

26. Republic of South Africa National Department of Health. Introduction of dolutegravir in the ARV programme. 2020.

27. Statistics South Africa (https://www.statssa.gov.za/publications/P0305/P03052022.pdf). Statistical Release P0305. Recorded live births. 2022. 2023.

28. Norton WE, Chambers DA. Unpacking the complexities of de-implementing inappropriate health interventions. Implementation Science. 2020;15: 2. doi:10.1186/s13012-019-0960-9

29. Burton C, Williams L, Bucknall T, Edwards S, Fisher D, Hall B, et al. Understanding how and why de-implementation works in health and care: research protocol for a realist synthesis of evidence. Syst Rev. 2019;8: 194. doi:10.1186/s13643-019-1111-8

30. Dorward J, Sookrajh Y, Khubone T, van der Molen J, Govender R, Phakathi S, et al. Implementation and outcomes of dolutegravir-based first-line antiretroviral therapy for people with HIV in South Africa: a retrospective cohort study. Lancet HIV. 2023;10: e284–e294. doi:10.1016/S2352-3018(23)00047-4

31. Riou J, Dupont C, Bertagnolio S, Gupta RK, Kouyos RD, Egger M, et al. Drivers of HIV-1 drug resistance to non-nucleoside reverse-transcriptase inhibitors (NNRTIs) in nine southern African countries: a modelling study. BMC Infect Dis. 2021;21: 1042. doi:10.1186/s12879-021-06757-6

32. Hauser A, Goldstein F, Reichmuth ML, Kouyos RD, Wandeler G, Egger M, et al. Acquired HIV drug resistance mutations on first-line antiretroviral therapy in Southern Africa: Systematic review and Bayesian evidence synthesis. J Clin Epidemiol. 2022;148: 135–145. doi:10.1016/j.jclinepi.2022.02.005

33. Hauser A, Kusejko K, Johnson LF, Günthard HF, Riou J, Wandeler G, et al. Impact of scaling up dolutegravir on antiretroviral resistance in South Africa: A modeling study. PLoS Med. 2020;17: e1003397. doi:10.1371/journal.pmed.1003397

34. UNAIDS. Fact Sheet 2026. 2026.

35. Zash R, Diseko M, Holmes LB, Jacobson DL, Caniglia E, Brummel S, et al. Prevalence of neural tube defects and major external structural abnormalities by antiretroviral treatment regimen in Botswana in 2014–22: a birth outcomes surveillance study. Lancet Glob Health. 2026; 104076. doi:10.1016/j.langlo.2026.104076

36. Greinacher A, Thiele T, Warkentin TE, Weisser K, Kyrle PA, Eichinger S. Thrombotic Thrombocytopenia after ChAdOx1 nCov-19 Vaccination. New England Journal of Medicine. 2021;384: 2092–2101. doi:10.1056/NEJMoa2104840

37. Forman R, Shah S, Jeurissen P, Jit M, Mossialos E. COVID-19 vaccine challenges: What have we learned so far and what remains to be done? Health Policy (New York). 2021;125: 553–567. doi:10.1016/j.healthpol.2021.03.013

38. Venter WDF, Lalla-Edward ST. Tsepamo 8 years on: women’s health remains an afterthought. Lancet Glob Health. 2026; 104104. doi:10.1016/j.langlo.2026.104104

