## Supplementary Table 1 for "Sex- and age-specific delays in uptake of dolutegravir-based antiretroviral therapy after national guidelines recommended its use for adults in six Southern African countries"

### Supplementary Figure 1. Flow chart of individuals included in the analysis.

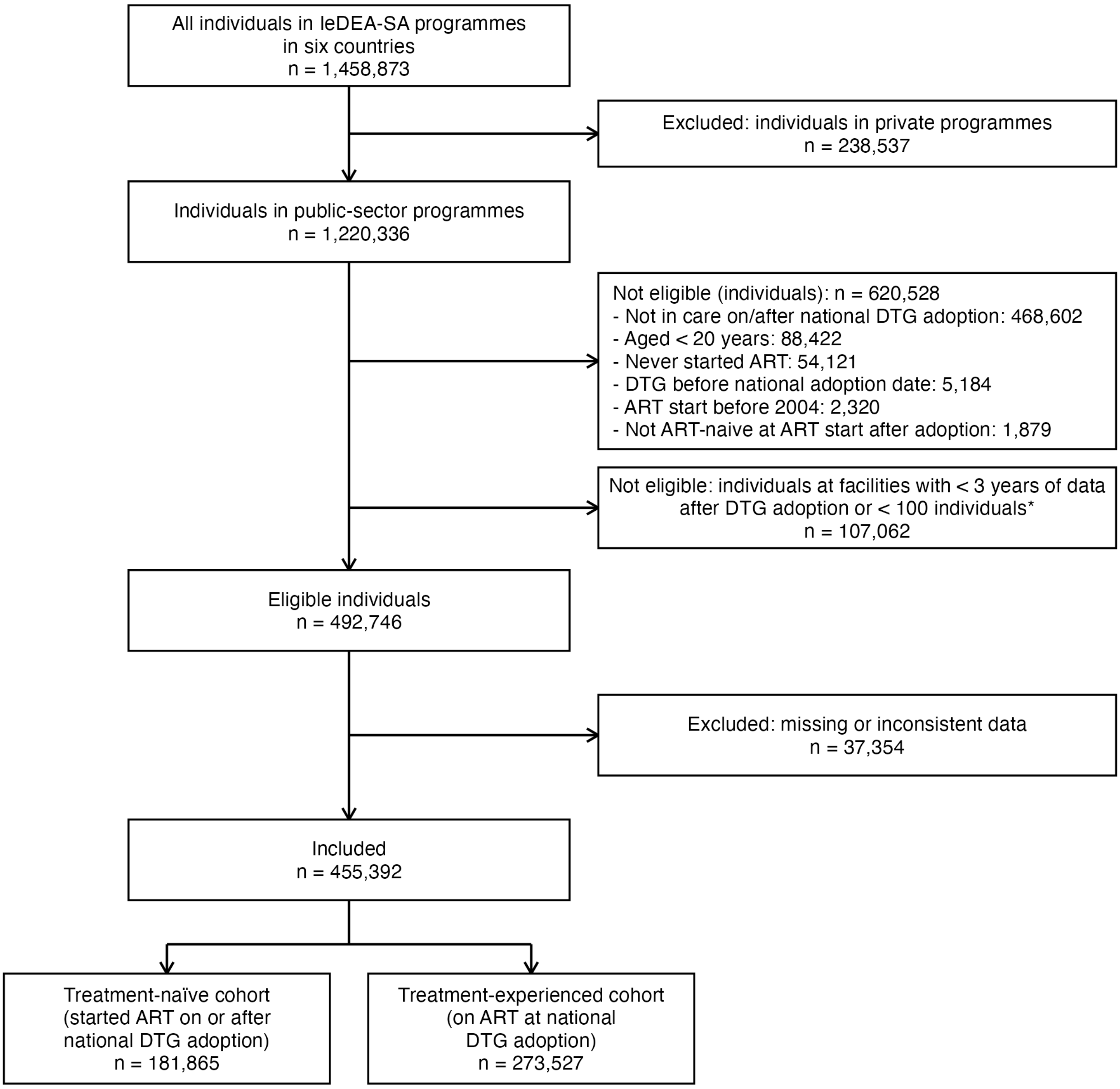


* 95% from CIDRZ (Zambia), where several facilities stopped contributing data less than three years after national DTG adoption.
